# Staging discordance between the 2025 European Atherosclerosis Society and American Heart Association cardiometabolic frameworks in US adults: a population-based analysis of NHANES 2011–2018

**DOI:** 10.64898/2026.12.26.26371431

**Authors:** Shi Li, Chengjun Jiang, Chen Qiu

## Abstract

**Background:** Two international frameworks now stage metabolic risk in adults—the 2025 European Atherosclerosis Society (EAS) systemic metabolic disorder consensus (three pathophysiology-based stages) and the American Heart Association (AHA) cardiovascular-kidney-metabolic (CKM) construct (five risk-based stages). No study has quantified how the two frameworks classify the same individuals, or which definitional decisions drive their disagreement.

**Methods:** Population-based analysis of four pooled NHANES cycles (2011–2018), non-pregnant adults ≥20 years with complete staging variables (n = 5,479; weighted to ≈220 million US adults). Both frameworks were operationalized verbatim—EAS from consensus Box 2 and its UK Biobank definitions, CKM from the 2023 AHA advisory—and we computed the weighted discordance rate and kappa, a counterfactual decomposition (aligning one definitional component at a time to the CKM rule), and a paired prognostic comparison (Harrell’s C for all-cause mortality, linked through 2019).

**Results:** The two systems agreed for only 31.1% of adults (discordance 68.9%; κ 0.121; linear-weighted κ 0.36; quadratic-weighted κ 0.60). The largest single cell (49.3%) comprised adults staged “early metabolic derangement” by EAS but “metabolic risk-factor stage” by CKM; 5.3% were CKM stage 2 but invisible to EAS (“lean-metabolic”). Decomposition showed 37.4 percentage points attributable to whether prediabetes forms a separate stage, 20.7 to the residual framework philosophy, 10.5 to the number of stages, and 4.5 to kidney definitions; BP thresholds contributed 0.0. EAS staging discriminated all-cause mortality significantly better than CKM staging (Harrell’s C 0.738 vs 0.686; paired bootstrap difference +0.052, 95% CI 0.029–0.077). Discordance was robust across five sensitivity operationalizations (57.4–69.7%).

**Conclusions:** Two contemporaneous international staging systems classify seven in ten US adults differently, and the divergence is driven by staging philosophy—chiefly the standing of prediabetes—rather than numeric thresholds. Clinicians and guideline users should recognize that an adult’s stage, and the management intensity it implies, depends on which framework is applied.

## Introduction

Metabolic risk now constitutes the dominant public-health burden in high-income countries, and its clinical management increasingly relies on staged frameworks that classify individuals along a trajectory from adiposity to organ damage [1,2]. The American Heart Association (AHA) formalized the cardiovascular-kidney-metabolic (CKM) construct in 2023, proposing stages 0–4 in which excess adiposity (stage 1), metabolic risk factors (stage 2), subclinical disease or risk equivalents (stage 3), and clinical cardiovascular disease (stage 4) form a risk-based ladder [1]; the 2026 AHA/ACC/ADA/ASN guideline operationalized this framework for clinical practice [3]. In 2025, the European Atherosclerosis Society (EAS) proposed the systemic metabolic disorder (SMD) consensus—a three-stage, pathophysiology-based system in which metabolic abnormalities without organ damage constitute stage 1, early organ damage (type 2 diabetes, steatohepatitis, chronic kidney disease) stage 2, and advanced multi-organ damage stage 3 [2].

The two frameworks differ in their organizing principle. CKM stages risk: any metabolic risk factor—hypertension, prediabetes, dyslipidemia—places an adult in stage 2 regardless of adiposity, because risk, not mechanism, defines the stage. EAS stages pathophysiology: metabolic abnormalities matter chiefly as accompaniments of dysfunctional adiposity, and the system reserves its middle stage for organ damage. Whether these philosophical differences translate into different stage assignments for real populations is unknown. A recent commentary called for recognizing both systems [4], national CKM staging estimates now exist for the United States [5–7], and the EAS system has begun to be applied in specific disease populations [8].

Conceptual comparisons of the two frameworks have been published [4], but no study has provided an individual-level empirical concordance estimate—a quantification of how the same adults are staged by both systems and which definitional decisions drive the divergence.

Quantifying such disagreement has a methodological lineage: in the lipid field, “discordance” analyses—comparing two risk markers within the same individuals and testing what their disagreement predicts—are a recognized framework for resolving which of two competing measures carries prognostic information [11]. We apply that logic here to a different object of comparison: not two lipid measures within one person, but two complete staging systems applied to one population.

Quantifying this alignment matters for three reasons. First, stage assignments carry management implications—CKM stage 2 triggers intensified risk-factor control, whereas EAS stage 1 implies early, potentially reversible derangement—so discordant staging implies discordant clinical advice for the same patient. Second, if the two systems disagree mainly on numeric thresholds, harmonization is feasible; if they disagree on staging philosophy, guideline committees must confront a conceptual, not a technical, divergence. Third, as registries and trials begin to stratify by these stages, the choice of framework determines cohort composition.

We therefore quantified cross-framework discordance in a nationally representative US sample, decomposed the discordance into its definitional sources, and characterized the adults whom the two systems classify differently.

## Methods

### Data source and study population

We used public-use data from four NHANES cycles (2011–2012 through 2017–2018). Adults aged ≥20 years who were not pregnant and had complete data on all staging variables were included (n = 5,479). NHANES protocols were approved by the NCHS Research Ethics Review Board; participants provided written informed consent.

*Data Availability Statement.* NHANES data are publicly available from the CDC National Center for Health Statistics (https://www.cdc.gov/nchs/nhanes/). Analysis code and the OSF analysis plan (https://osf.io/pu34a) are available; the analysis code is available from the corresponding author on reasonable request.

### Staging definitions

#### EAS SMD staging

was operationalized from the 2025 consensus (Box 2) and the consensus’s own UK Biobank definitions [2]: prediabetes, HbA1c 5.7–6.4% or fasting plasma glucose (FPG) 100–125 mg/dL; type 2 diabetes (T2D), self-report, HbA1c ≥6.5%, or FPG ≥126 mg/dL; overweight, BMI ≥25 kg/m^2^ or waist circumference ≥88 (women)/102 (men) cm; hypertension, SBP >140 or DBP >90 mm Hg; atherogenic dyslipidemia, triglycerides ≥177 mg/dL or non-HDL-C ≥131 mg/dL; hepatic steatosis, fatty liver index (FLI) ≥60 [9]; albuminuria, urine albumin-to-creatinine ratio (UACR) ≥26 mg/g with eGFR ≥60. Stages were assigned hierarchically: stage 3 = self-reported CVD (myocardial infarction, coronary heart disease, stroke, or heart failure) or eGFR <60; stage 2 = T2D or albuminuria; stage 1 = prediabetes alone or overweight plus ≥1 of (steatosis, hypertension, dyslipidemia); stage 0 = none.

#### CKM staging

followed the 2023 AHA advisory [1], operationalized as in recent NHANES applications [5]: stage 4 = self-reported CVD; stage 3 = very high-risk CKD (eGFR <30 or UACR ≥300); stage 2 = any metabolic risk factor (BP ≥130/80, prediabetes, T2D, triglycerides ≥150 mg/dL, HDL <40 [men]/<50 [women] mg/dL, eGFR <60, or UACR ≥30); stage 1 = BMI ≥25 or waist ≥88/102 cm; stage 0 = none.

eGFR used the 2021 race-free CKD-EPI creatinine equation [10]. FLI = 100 × exp(0.953×ln TG + 0.139×BMI + 0.718×ln GGT + 0.053×waist − 15.745)/(1 + exp(…)) [9].

### Statistical analysis

Survey-weighted estimates used 2-year examination weights divided by four (WTMEC2YR/4) with PSU/strata design. (1) We cross-tabulated EAS × CKM stages and computed the weighted discordance rate and Cohen’s kappa; because stages are ordinal, we additionally report linear- and quadratic-weighted kappa (linear weighting penalizes disagreement proportionally to stage distance; quadratic weighting penalizes the square of the distance, treating one-stage and two-stage disagreements as more distinct). The linear-weighted kappa is our primary ordinal measure; the quadratic-weighted kappa is reported as a sensitivity. (2) For decomposition, we re-computed discordance after aligning one definitional component at a time to the CKM rule—BP threshold (140/90→130/80), removal of the steatosis item, moving prediabetes from EAS stage 1 to stage 2, CKM kidney rules, merging CKM stages 3/4, and CKM dyslipidemia definition—and defined each component’s contribution as baseline discordance minus aligned discordance; the residual after aligning all components was interpreted as the structural (philosophy) component. An order-independent average marginal contribution (Shapley-style) decomposition is reported in the eMethods. (3) We profiled the two principal discordant groups. (4) Prognosis: with NCHS-linked mortality through 2019, we compared Harrell’s C of the two staging systems for all-cause and cardiovascular death; the paired difference in C was estimated with 1,000 nonparametric bootstrap resamples (unweighted; paired C-index comparisons of ordinal predictors are not implemented in survey software). Sensitivities: FPG-only and HbA1c-only glycemic definitions, UACR threshold 30 mg/g, and FIB-4 ≥1.3 added to EAS stage 2. Analyses were performed in R 4.5.3. The analysis plan was registered retrospectively on OSF (https://osf.io/pu34a); hypotheses and kill criteria (discordance <5% or kappa >0.9 voiding the study) were written before analysis.

## Results

The analytic sample comprised 5,479 adults (weighted ≈220 million). EAS assigned 20.2% to stage 0, 52.1% to stage 1, 15.9% to stage 2, and 11.8% to stage 3; CKM assigned 9.1%, 10.8%, 70.1%, 1.2%, and 8.8% to stages 0–4 (Table 1). The modal adult was “early” under EAS and “metabolic risk-factor stage” under CKM.

**Table 1.**
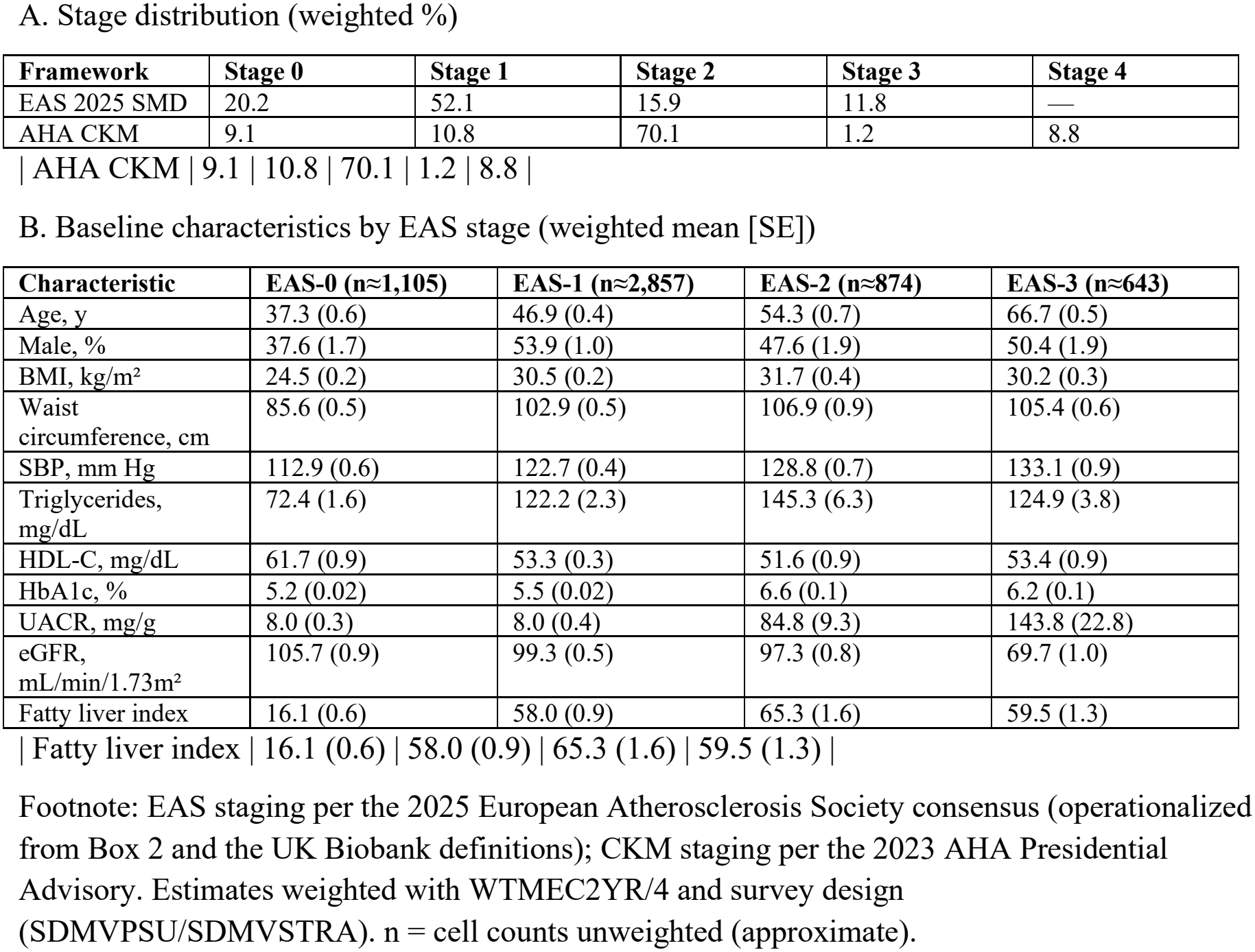
Weighted stage distribution and baseline characteristics by EAS stage.

| A. Stage distribution (weighted %) |  |  |  |  |  |
| **Framework** | **Stage 0** | **Stage 1** | **Stage 2** | **Stage 3** | **Stage 4** |
|---|---|---|---|---|---|
| EAS 2025 SMD | 20.2 | 52.1 | 15.9 | 11.8 | — |
| AHA CKM | 9.1 | 10.8 | 70.1 | 1.2 | 8.8 |
| \| AHA CKM \| 9.1 \| 10.8 \| 70.1 \| 1.2 \| 8.8 \| |  |  |  |  |  |
| B. Baseline characteristics by EAS stage (weighted mean [SE]) |  |  |  |  |  |
| **Characteristic** | **EAS-0 (n≈1,105)** | **EAS-1 (n≈2,857)** | **EAS-2 (n≈874)** | **EAS-3 (n≈643)** |  |
| Age, y | 37.3 (0.6) | 46.9 (0.4) | 54.3 (0.7) | 66.7 (0.5) |  |
| Male, % | 37.6 (1.7) | 53.9 (1.0) | 47.6 (1.9) | 50.4 (1.9) |  |
| BMI, kg/m<sup>2</sup> | 24.5 (0.2) | 30.5 (0.2) | 31.7 (0.4) | 30.2 (0.3) |  |
| Waist circumference, cm | 85.6 (0.5) | 102.9 (0.5) | 106.9 (0.9) | 105.4 (0.6) |  |
| SBP, mm Hg | 112.9 (0.6) | 122.7 (0.4) | 128.8 (0.7) | 133.1 (0.9) |  |
| Triglycerides, mg/dL | 72.4 (1.6) | 122.2 (2.3) | 145.3 (6.3) | 124.9 (3.8) |  |
| HDL-C, mg/dL | 61.7 (0.9) | 53.3 (0.3) | 51.6 (0.9) | 53.4 (0.9) |  |
| HbA1c, % | 5.2 (0.02) | 5.5 (0.02) | 6.6 (0.1) | 6.2 (0.1) |  |
| UACR, mg/g | 8.0 (0.3) | 8.0 (0.4) | 84.8 (9.3) | 143.8 (22.8) |  |
| eGFR, mL/min/1.73m<sup>2</sup> | 105.7 (0.9) | 99.3 (0.5) | 97.3 (0.8) | 69.7 (1.0) |  |
| Fatty liver index | 16.1 (0.6) | 58.0 (0.9) | 65.3 (1.6) | 59.5 (1.3) |  |
| \| Fatty liver index \| 16.1 (0.6) \| 58.0 (0.9) \| 65.3 (1.6) \| 59.5 (1.3) \| |  |  |  |  |  |

Footnote: EAS staging per the 2025 European Atherosclerosis Society consensus (operationalized from Box 2 and the UK Biobank definitions); CKM staging per the 2023 AHA Presidential Advisory. Estimates weighted with WTMEC2YR/4 and survey design (SDMVPSU/SDMVSTRA). n = cell counts unweighted (approximate).

### Discordance

The systems agreed for only 31.1% of adults (discordance 68.9%; κ 0.121). Discordance concentrated in adjacent stages (linear-weighted κ 0.36; quadratic-weighted κ 0.60): the frameworks rarely disagreed by more than one stage. The largest cell (49.3%) was EAS-1 × CKM-2: nearly half of US adults are classified “early metabolic derangement” by EAS but “metabolic risk factors requiring management” by CKM. Three further discordant groups were notable: 5.3% (EAS-0 × CKM-2) were CKM stage 2 but entirely invisible to EAS—the “lean-metabolic” group; 5.5% (EAS-1 × CKM-1) had overweight plus steatosis, which EAS counts as stage 1 but CKM does not recognize; and 4.1% (EAS-0 × CKM-1) had adiposity without any trait EAS counts (Table 2, Figure 1).

**Table 2.** Cross-classification of EAS SMD and AHA CKM stages (weighted %)

| **EAS stage** | **CKM 0** | **CKM 1** | **CKM 2** | **CKM 3** | **CKM 4** |
|---|---|---|---|---|---|
| EAS 0 | 8.8 | 4.1 | 5.3 | 0 | 0 |
| EAS 1 | 0 | 5.5 | 49.3 | 0 | 0 |
| EAS 2 | 0 | 0 | 15.2 | 0.8 | 0 |
| EAS 3 | 0 | 0 | 2.6 | 0.3 | 8.3 |

\| EAS 3 \| 0 \| 0 \| 2.6 \| 0.3 \| 8.3 \|
Overall agreement: 31.1%; discordance: 68.9%; weighted κ: 0.121.
Footnote: Bold = principal discordant cell. The single largest cell (49.3%) comprises adults staged "early metabolic derangement" by EAS but "metabolic risk-factor stage" by CKM.

**Figure 1.**
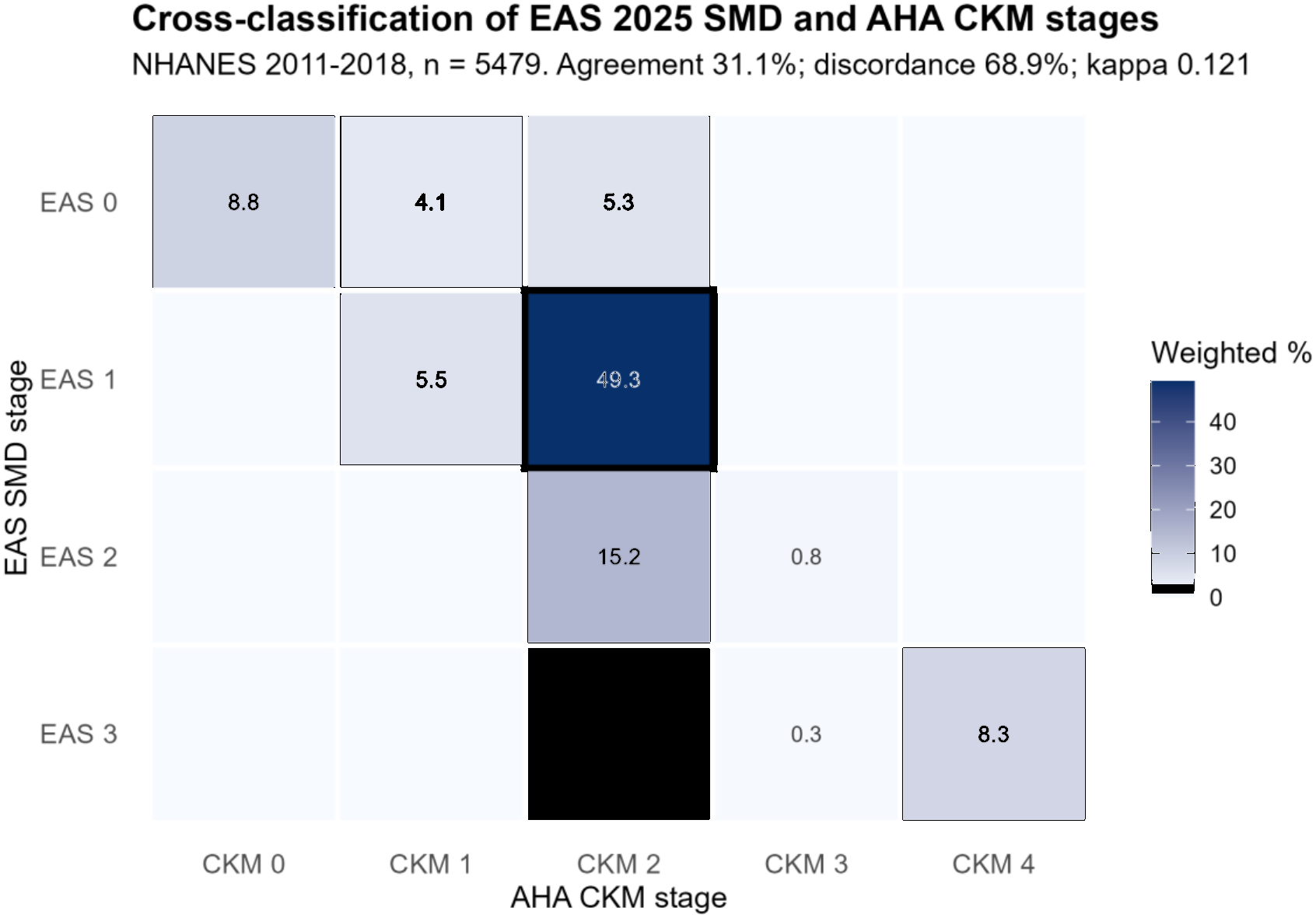
Cross-classification of EAS 2025 systemic metabolic disorder (SMD) and AHA cardiovascular-kidney-metabolic (CKM) stages in US adults (NHANES 2011–2018; n = 5,479; weighted %). Rows are EAS stage 0–3; columns are CKM stage 0–4. Cell values are weighted percentages of the population. The largest discordant cell (EAS stage 1 × CKM stage 2; 49.3%) comprises adults classified as “early metabolic derangement” by EAS but “metabolic risk-factor stage” by CKM; 5.3% (EAS stage 0 × CKM stage 2) are CKM stage 2 but invisible to EAS (“lean-metabolic”). Agreement: 31.1% (κ 0.121).

### Falsification of a single-cell artifact

To test whether the discordance was an artifact of its single largest cell, we removed the EAS-1 × CKM-2 cell and recomputed discordance in the remaining 50.7% of the population. Discordance remained 41.4 percentage points (κ 0.419)—still substantial and far from agreement. The single-cell artifact hypothesis is therefore rejected: high discordance does not depend on any one cell, and even without its largest source two in five adults are still assigned different stages.

### Decomposition

Aligning the prediabetes rule alone—moving prediabetes from a standalone EAS stage 1 into stage 2, as CKM does—eliminated 37.4 percentage points of discordance, the largest single source. Aligning the number of stages (merging CKM 3/4) removed 10.5 points; kidney definitions 4.5. Aligning BP thresholds removed 0.0 points—the 130/80-versus-140/90 divide contributed nothing, because EAS’s metabolic traits are alternatives and other traits already capture those adults. The steatosis item and dyslipidemia definitions reduced discordance (−1.1, −1.9). After aligning every measurable component, 20.7 percentage points of discordance remained—the framework-philosophy component: CKM treats metabolic risk factors as an independent stage regardless of adiposity, whereas EAS treats them as meaningful only alongside overweight (Table 3, Figure 2). These sequential contributions are policy-relevant (“how much would changing one definition help?”). In an order-independent supplementary decomposition, average marginal contributions were near zero—no single component reduces discordance on average, indicating that the divergence is structurally coupled rather than attributable to isolated definitions (eMethods).

**Table 3.** Attribution of framework discordance (counterfactual alignment)

| **Source of divergence** | **Contribution to discordance (percentage points)** |
|---|---|
| Prediabetes as a separate stage (EAS stage 1 vs CKM stage 2) | +37.4 |
| Number of stages (CKM stage 4 for clinical CVD; EAS 3-stage system) | +10.5 |
| Kidney definitions (eGFR/UACR rules) | +4.5 |
| BP thresholds (130/80 vs 140/90) | +0.0 |
| Hepatic steatosis item (EAS only) | −1.1 |
| Dyslipidemia definitions | −1.9 |
| Residual after aligning all the above (framework philosophy: metabolic risk factors as an independent stage) | +20.7 |

\| Residual after aligning all the above (framework philosophy: metabolic risk factors as an independent stage) \| +20.7 \|
Footnote: Contribution = baseline discordance (68.9%) − discordance after aligning one component at a time to the CKM rule. Negative values indicate the component reduces discordance. Residual = discordance remaining when all measurable components are aligned (structural/philosophical difference).

**Figure 2.**
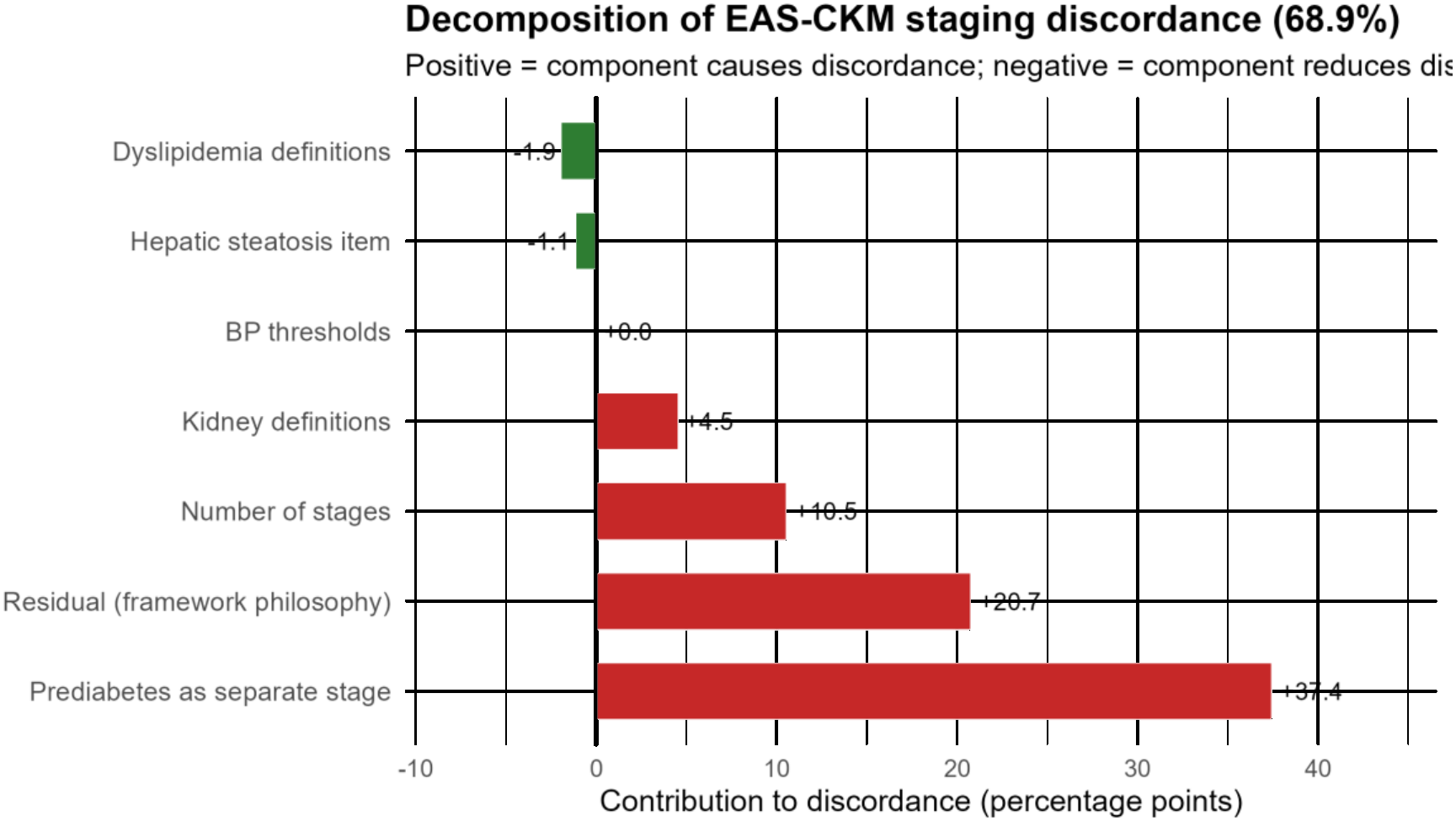
Decomposition of EAS–CKM staging discordance (counterfactual alignment, percentage points). Bars show the contribution of each definitional component to the 68.9% baseline discordance: prediabetes as a separate stage (+37.4), framework philosophy residual (+20.7), number of stages (+10.5), kidney definitions (+4.5), dyslipidemia (−1.9), hepatic steatosis item (−1.1), and BP thresholds (0.0). Contribution = baseline discordance minus discordance after aligning that component to the CKM rule.

### Discordant groups

The lean-metabolic group (EAS-0 × CKM-2; n = 282) was younger (40.8 vs 47.8 years), with near-normal anthropometry (BMI 24.1; waist 85.8 cm), low triglycerides (92.7 mg/dL), and low FLI (21.5), reaching CKM stage 2 through blood-pressure and glycemic traits; the obese-metabolic group (EAS-1 × CKM-2; n = 2,459) had BMI 30.2 and FLI 56.9 (Table 4).

**Table 4.**
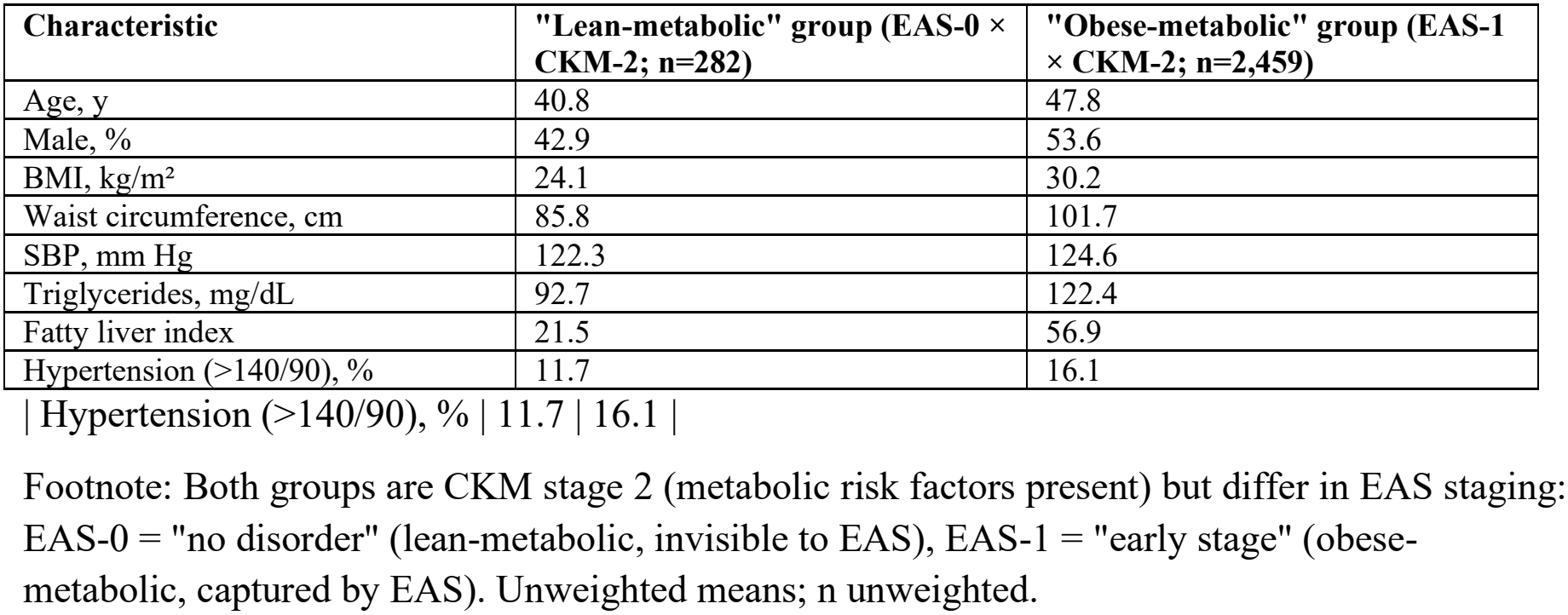
Characteristics of adults discordantly staged by CKM stage 2.

### Sensitivity

Discordance ranged from 57.4% (FIB-4 added to EAS stage 2) to 69.7% (UACR ≥30 threshold); no operationalization approached agreement.

### Prognostic comparison

As a second pillar, we compared how well each staging system discriminates all-cause mortality, using NHANES-linked mortality through 2019 (n = 5,465; 252 deaths). EAS staging discriminated all-cause mortality significantly better than CKM staging (Harrell’s C 0.738 vs 0.686; paired bootstrap difference +0.052, 95% CI +0.029 to +0.077; 1,000 resamples; unweighted, exploratory). Among adults at stage ≥2 in either system, the gap was similar (0.728 vs 0.668); for cardiovascular death (73 events) the point estimates were consistent (0.772 vs 0.760) but events were too few for stable inference, as were stage-1 events, mirroring the young mean age of that stratum. Taken with the decomposition, these results suggest that the additional stage architecture of CKM does not purchase additional mortality discrimination: the simpler, pathophysiology-based EAS staging is at least as informative, and nominally more so.

## Discussion

The primary estimand of this study is the weighted discordance rate (68.9%, κ 0.121); all other results are decomposition or sensitivity analyses serving it. A reader may ask whether this result is trivial—after all, two systems built on different definitions must differ. We believe three features make the quantification nontrivial. First, unlike journal-ranking schemes, staging systems carry testable consequences: the stage assigned determines management intensity, so disagreement between frameworks is disagreement about what to do, not about labels. Second, the magnitude was unknown ex ante: discordance could plausibly have been small (harmonizable thresholds) or large (incommensurable systems); the observed 68.9%—with a further demonstration that discordance is concentrated in adjacent stages—is a quantitative fact, not a restatement of the obvious. Third, the attribution is counterintuitive: the widely discussed BP threshold divide contributed nothing, whereas the standing of prediabetes contributed more than half—an answer that could not have been anticipated from the guideline texts alone. These three properties are what a harmonization committee would need to act, and they are not derivable without the analysis reported here.

We also tested an alternative explanation capable of overturning the main conclusion—that the high discordance is merely an artifact of its single largest cell. Removing that cell (EAS-1 × CKM-2, 49.3% of adults) left discordance at 41.4 percentage points (κ 0.419) among the remaining 50.7% of the population. The single-cell artifact hypothesis is rejected: the two frameworks disagree for a substantial fraction of US adults not captured by any one discordant group.

In this first alignment of the EAS 2025 SMD and AHA CKM staging systems in the same nationally representative sample, the two contemporaneous frameworks classified seven in ten US adults differently (κ 0.121). The discordance was not a matter of numeric thresholds—the much-debated 130/80-versus-140/90 divide contributed nothing—but of staging philosophy: 37.4 percentage points from the standing of prediabetes, and a further 20.7 from whether metabolic risk factors deserve an independent stage absent adiposity. Clinically, the same adult may be told “early, potentially reversible derangement—lifestyle first” under EAS and “metabolic risk-factor stage—intensify management” under CKM. We emphasize that this staging discordance extends—rather than repeats—the established lipoprotein “discordance” literature. There, the disagreement is between lipid measures within one individual (e.g., sdLDL-C/LDL-C discordance) [11], and its prognostic value has made discordance analysis a recognized tool for resolving competing measures. Here the disagreement is between two complete staging systems applied to one population, which we show is resolved by the same logic: decompose the discordance, and test whether either system purchases additional prognostic discrimination.

The prediabetes finding is the most consequential. EAS places prediabetes alone in stage 1, reflecting its pathophysiology-based logic (insulin resistance without organ damage); CKM places any metabolic risk factor, including prediabetes, in stage 2, reflecting its risk-based logic. Because prediabetes affects roughly one-third of US adults, this single decision moves tens of millions of people between an early and a management stage. The lean-metabolic group (5.3%) exposes the complementary blind spot: adults whose metabolic risk factors arise without adiposity are invisible to EAS, a system built around adiposity-driven disease, yet are exactly whom a risk-based system is designed to capture. As CKM-stage-2 analyses proliferate [5–7], readers should note that a substantial fraction of this group would be staged 0 or 1 by the European system.

Our decomposition method—counterfactual alignment of one component at a time—offers a template for comparing any two staging or classification systems and moves the debate from “which thresholds” to “which philosophy.” The residual 20.7-point component we label “philosophy” is an *inference by residues* (Mill’s method of residues), not a direct measurement: it is the discordance that remains after every measurable definitional component has been aligned, attributed to the one unaligned structural difference—whether metabolic risk factors form an independent stage. It is a named remainder, not an independently observed entity; the order-independent average-marginal-contribution decomposition (no single component reducing discordance on average) is what licenses attributing the remainder to structure rather than to an omitted parameter. The prognostic comparison completes the argument—the extra architecture of CKM purchases no additional mortality discrimination (C-index 0.686 vs 0.738 for EAS), so the philosophical divergence is not buying predictive power.

### Limitations

NHANES lipids are fasting, whereas the EAS operationalization used non-fasting values; blood pressure was a single examination; the EAS stage-2 subclinical-atherosclerosis item (SCORE 5–10%) and the CKM stage-3 PREVENT ≥20% risk equivalent were not implemented (the latter replaced by very high-risk CKD, following operational CKM practice [5]); self-reported CVD underlies both systems’ top stages. The study is cross-sectional and does not adjudicate which system better predicts outcomes; our prognostic comparison found EAS staging significantly better at discriminating all-cause death (paired bootstrap difference +0.052, 95% CI 0.029–0.077), but the comparison is unweighted, exploratory, and stage-1 event counts were insufficient for stable inference. The primary concordance analyses are survey-weighted, whereas the paired C-index comparison is unweighted because paired comparisons of ordinal predictors are not implemented in survey software; this difference in weighting should be borne in mind when comparing the two sets of results. FLI and HbA1c-based prediabetes are approximations of the original definitions.

A conceptual caveat: we quantify discordance because stage assignment carries management implications, but we do not assume that all discordance is error. The two frameworks may legitimately differ by design—CKM stages risk, EAS stages pathophysiology—so that for some adults the “disagreement” is intentional rather than a defect. What our estimate establishes is the magnitude and source of the divergence, not that agreement is the goal; a harmonization decision is a normative choice that our data cannot make. Separately, because the EAS definitions were derived partly in UK Biobank while the present sample is US NHANES, part of the observed cross-framework difference could reflect population-context mismatch between the two derivation settings rather than pure framework philosophy; we cannot separate these components with the present data, and the discordance estimate should be read as the difference between the two frameworks as applied to this population, not as a property attributable solely to one system’s rules.

## Conclusions

Two contemporaneous international staging systems classify seven in ten US adults differently, and the divergence is philosophical, not technical. Harmonization efforts, and the clinicians and guideline committees who use these frameworks, should focus first on the standing of prediabetes and on whether metabolic risk factors warrant an independent stage—decisions with direct consequences for the management advice given to roughly half the adult population.

## Data Availability

All data are publicly available from the National Health and Nutrition Examination Survey (NHANES), CDC: https://wwwn.cdc.gov/nchs/nhanes/. Analysis code is available on request.

## Acknowledgments

None

